# Patterns of Family Caregiver Utilization of a Digital Pain Management Intervention for People Living With Dementia

**DOI:** 10.64898/2026.12.21.26371136

**Authors:** Jennifer Zeng, Ishi Patel, Ryan Boniecki, Gabriel Vald, Moaiz Abrar, Ibrahim Demir, Yusuf Sermet, Nai-Ching Chi

## Abstract

**Context:** Alzheimer’s and related dementias (ADRD) are a significant burden for family caregivers, who often struggle to identify, assess, and communicate pain experienced by their care recipients. This can often lead to miscommunication and mistreatment, which leads to accelerated cognitive decline and a higher number of hospital and emergency visits. Digital interventions may provide accessible resources to support caregiver decision-making, yet patterns of engagement with these tools remain poorly understood.

**Objective:** To address this gap, our team developed the PACE-App, which is a web-based intervention supporting dementia-related pain management.

**Methods:** A secondary quantitative analysis of app usage data was conducted among 18 family caregivers participating in a two-arm feasibility trial. Hotjar analytics were used to examine adoption, retention, usability, and feasibility. Information was collected from baseline participant demographics, app analytics, and caregiver-reported usability surveys and analyzed thematically for feedback and improvement.

**Results:** All 18 caregivers engaged with the app during the first week, with 14 (77.8%) remaining active in week four. Engagement varied among participants. The pain diary demonstrated the highest adoption (100%), averaging 15.83 entries per caregiver. Assessments were used by 88.9% of participants, followed by tailored strategies (66.7%) and the information library (38.9%). Interactive and personalized features demonstrated greater adoption than general information resources.

**Conclusion:** These preliminary findings suggest that caregivers may preferentially engage with interactive features that address their immediate caregiving needs. With information condensed into one usable interface, the PACE-App can be a promising tool for improving caregiver understanding, managing dementia-related pain, and communication with providers.

**Key Message:** Dementia-related pain significantly disrupts quality of life, and dementia care falls on immediate family caregivers. The PACE-App seeks to provide caregivers with evidence-based resources to guide decision-making about pain assessment and management.

## Introduction

Alzheimer’s disease and related dementias (ADRD) affect an estimated 7.4 million Americans aged 65 and older, with prevalence expected to nearly double by 2060 as the population ages (Alzheimer’s Association, 2026). Progressive cognitive and functional decline increases reliance on family caregivers, who provide the majority of care for individuals living with ADRD in the community. There are more than 13 million family caregivers who provide care for individuals with ADRD, and they provide an average of 20-40 hours of care per week (Alzheimer’s Association).

Pain is a common yet frequently underrecognized and undertreated symptom in people living with dementia, as communication difficulties often limit reliable self-report (Hadjistavropoulous et al., 2014). Poor pain recognition has been associated with worsening neuropsychiatric symptoms, functional decline, increased emergency room visits and hospitalizations, and greater caregiver burden (Nah et al, 2018; Hunt et al., 2018; Benner et al., 2018).

Digital platforms are becoming increasingly important for dementia care, a trend accelerated by the COVID-19 pandemic and increasing rates of caregiver technology use, with approximately 80% of family caregivers who reported using technology for caregiving (AARP, 2025). Interventions to assess pain using AI facial analysis rather than traditional self-report have demonstrated usability and adaptability for caregivers (Felix et al., 2026; Pu et al., 2023; McGaffin et al., 2026). Their focus on proper pain assessment and behavioral documentation using facial technology has demonstrated high usability in patients who are non-verbal or moderately-to-severely cognitively impaired (Atee et al., 2017).

Current digital interventions focus primarily on pain assessment for caregivers and are often tailored towards healthcare professionals rather than informal caregivers. Although these interventions are important for accurately characterizing pain, these technologies have focused on symptom detection and are not designed to help caregivers interpret and understand observations, which can translate into actionable care decisions and improve a patient’s quality of life.

Very few pain management interventions have been designed for informal caregivers of patients with dementia (Turner et al., 2025; Porter et al., 2021; Stevens et al., 2025; Ye et al., 2023). These interventions often require multiple in-person training sessions which require substantial time commitment from informal caregivers who face significant time constraints and emotional burden, as not everyone has time to attend training or receive real-time support, which limits scalability. Additionally, these tools are limited in scope, focusing primarily on information delivery and symptom detection rather than caregiver understanding. Caregivers require personalized, context-aware, and real-time guidance. Tailored strategies and tips can ease both patient symptoms and caregiver burden, which can substantially improve a patient’s quality of life. Digital solutions must provide contextual information and enhance engagement through a collaborative interface that reinforces patient and caregiver understanding.

To address gaps in caregiver support and education, our team developed the Pain Control Enhancement (PACE) app, a web-based intervention funded by the Alzheimer’s Association. The PACE-App empowers caregivers by providing accessible resources to assess, document, and manage dementia-related pain while promoting caregiver well-being. Through the app, caregivers can record pain behaviors using an electronic pain diary that tracks symptoms and trends over time, creating information that can be shared with healthcare providers. The app also offers evidence-based educational resources on nonpharmacologic pain management, medication considerations, and caregiver self-care strategies (Chi et al., 2024). To understand how family caregivers use digital tools to support their pain management, this study conducted a secondary data analysis of app usage collected during our feasibility clinical trial.

## Methods

This study quantitatively analyzed app usage from the PACE-App feasibility clinical trial (NCT07032350). The study was approved by the Institutional Review Board (HawkIRB: 20250715). All participants provided written informed consent prior to enrollment.

PACE-App usage data from 18 family caregivers were analyzed. Participants were predominantly adults aged 60 or older, with varying educational and caregiving backgrounds. Participants were recruited between May 2025 and May 2026. Eligibility criteria included English-speaking adults aged 18 years or older responsible for managing pain, medication treatment, and daily nonpharmacological therapies for a person with ADRD experiencing pain for at least 3 months within the last 3 years. Professional caregivers, non-English speakers, and caregivers not managing pain were excluded from this study. Participants were recruited through community outreach, social media, caregiver registries, professional newsletters and flyers, colleague referrals, university mass email, and the electronic health record system at University of Iowa Hospitals and Clinics. Roughly a third of the sample lived in rural communities. During the study, participant engagement and data collection were affected by conflicts with personal schedules (n=5), changes in diagnosis (n=1), and technical difficulties with app integration (n=2).

**Figure 1.**
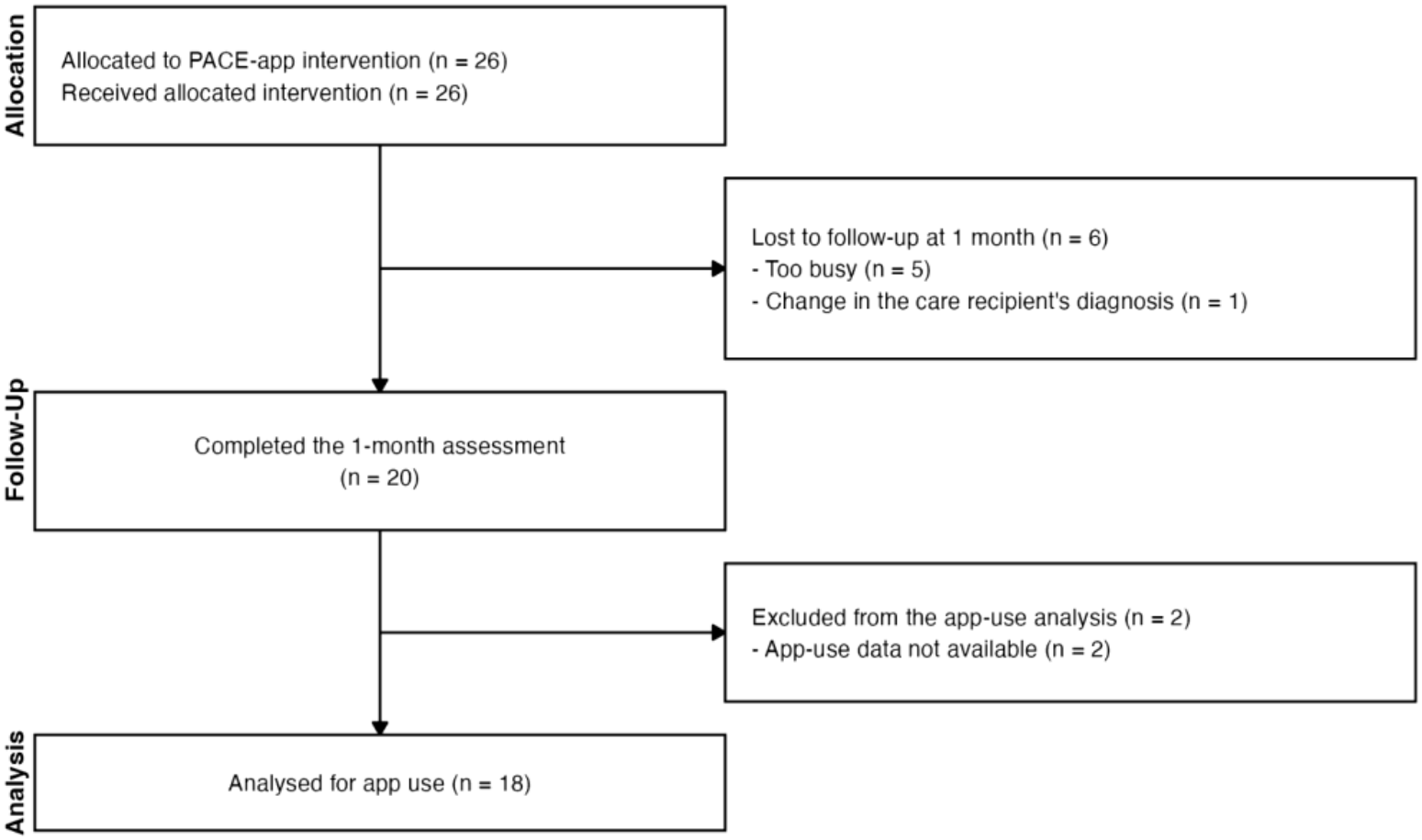
Participant adoption and retention.

Quantitative data were analyzed using descriptive statistics to characterize adoption, retention, and feature utilization. Descriptive statistics, including frequencies, percentages, means and standard deviations, were calculated in Microsoft Excel (Microsoft Corp., Redmond, WA, USA). Adoption was defined as completion of account registration and app engagement at least once within the first 14 days of enrollment, whereas retention referred to the number of weeks in which a caregiver exhibited any nonzero activity. Weekly activity was measured by weekly login frequency and feature utilization. Overall activity was summarized, and the number and percentage of caregivers active for ≥1, ≥2, ≥3, and ≥4 weeks were calculated.

Feature engagement was assessed using app usage data collected through the integrated Hotjar software. Over the four-week trial, the software tracked weekly participant usage (average time, time range, total time, and entry count) across the tutorial, assessments, tailored strategies, pain diary, and library features.

Pain diary utilization was measured by the number of completed entries saved within the application, excluding incomplete or unsaved records. Assessment completion was defined as the submission of responses to all 13 screening questions. Caregivers were categorized into four usage groups based on pain diary entry frequency: low (<5 entries), moderate (5–9 entries), moderate-to-high (10–19 entries), and high (≥20 entries). These exploratory categories were used to characterize variability in caregiver engagement.

## Results

### Participant Characteristics

#### Demographic Characteristics

Study recruitment is ongoing; the data presented in this study reflect the eighteen participants who have completed the testing during the duration of the analysis. Baseline characteristics demonstrate that caregivers in the intervention group had a mean age of 66.2 years, were predominantly female (66.7%), and White (88.9%). Many identified as non-Hispanic (93.8%) and had education beyond high school (94.4%). Around 55.6% of caregivers were not employed. The majority lived with the care recipient (64.7%). Care recipients had a mean age of 80.2 years old and were predominantly White (88.9%).

**Table 1.** Characteristics of Caregivers Included in the App-Use Analysis.

| **Characteristic** | **App-use sample (n = 18)** |
|---|---|
| **Caregivers, M (SD)** |  |
| Age in years | 66.2 (10.9) |
| Caregiving hours per week | 55.6 (57.9) |
| Length of caregiving, years | 6.3 (4.6) |
| Length managing pain, years | 5.9 (4.9) |
| Digital health literacy | 9.9 (2.7) |
| **Care recipients, M (SD)** |  |
| Age in years | 80.2 (8.7) |
| Number of pain medications | 2.2 (1.3) |
| Number of nonpharmacologic therapies | 3.6 (1.6) |
| Number of comorbidities | 3.6 (2.4) |
| Number of pain types | 1.4 (0.7) |
| **Caregivers, n (%)** |  |
| Sex, male | 6 (33.3%) |
| Female | 12 (66.7%) |
| Race, White | 16 (88.9%) |
| Other race | 2 (11.1%) |
| Ethnicity, non-Hispanic<sup>b</sup> | 15 (93.8%) |
| Hispanic | 1 (6.2%) |
| Education, high school or less | 1 (5.6%) |
| More than high school | 17 (94.4%) |
| Employment, not employed | 10 (55.6%) |
| Employed | 8 (44.4%) |
| Lives with care recipient, yes<sup>a</sup> | 11 (64.7%) |
| Relationship to care recipient, spouse<sup>a</sup> | 8 (47.1%) |
| Parent | 9 (52.9%) |
| **Care recipients, n (%)** |  |
| Sex, male | 3 (16.7%) |
| Female | 15 (83.3%) |
| Race, White | 16 (88.9%) |
| Other race | 2 (11.1%) |
| Ethnicity, non-Hispanic<sup>c</sup> | 14 (93.3%) |
| Hispanic | 1 (6.7%) |
| Education, high school or less | 6 (33.3%) |
| More than high school | 12 (66.7%) |
| Functional Assessment stage, early | 4 (22.2%) |
| Moderate | 9 (50.0%) |
| Late | 5 (27.8%) |
| Verbalizes pain, yes | 15 (83.3%) |
| Any acute care use for pain at baseline, yes | 6 (33.3%) |
| Dementia type, Alzheimer's | 8 (44.4%) |
| Vascular | 3 (16.7%) |
| Lewy body | 1 (5.6%) |
| Frontotemporal | 1 (5.6%) |
| Mixed | 1 (5.6%) |

*Note.* Values are M (SD) or n (%). <sup>a</sup> n = 1 missing. <sup>b</sup> n = 2 missing. <sup>c</sup> n = 3 missing.

### Adoption and Retention

#### Retention

The data demonstrated that 100% of caregivers remained engaged throughout the first week of the study. 77.8% of the caregivers demonstrated app usage during the fourth week.

#### Engagement Trends

Weekly active use declined gradually over the intervention period. All 18 participants with available analytics were active during Week 1, compared with 17 (94.4%) during Week 2, 16 (88.9%) during Week 3, and 14 (77.8%) during Week 4. Thus, engagement remained relatively high throughout the month, although use decreased over time.

The trend in decline was not consistent among the various participants. The data demonstrates inconsistency in relation to engagement. While certain caregivers portrayed consistent use through the duration of the study, others engaged more sporadically. Despite the inconsistency in engagement, for all users the pain diary was the most frequently assessed feature across all weeks.

### Feature-Level Engagement

The secondary outcomes of this study focused on the patterns of feature engagement. These features included: tutorial, assessments, pain diary, tailored strategies, and library.

#### Pain Diary

Similarly, engagement with the app features varied across the caregivers; however, the pain diary was the most widely adopted feature among all the participants (100%). Participants recorded an average of 15.83 entries each. This accounted for the largest amount of time spent in the app, nearly 14 times longer than all other app features combined.

#### Assessments

The assessments feature had the second-highest adoption rate, with a relatively short mean interaction duration of 1.00 minute and an average of two completions per user.

#### Tailored Strategies

Tailored strategies were used by 66.7% of the caregivers, averaging 7.37 minutes on an average of 4.58 strategies.

#### Tutorial and Library

In contrast, engagement with the tutorial (5/18, 27.8%) and library (7/18, 38.9%) features remained relatively low, suggesting more targeted use. Overall, the trend suggests users engage more with personalized features than the standard informational features.

### Usage Patterns

The data demonstrated that app usage was not uniform among the caregivers. While certain caregivers engaged more frequently, others did so sporadically. Caregivers were categorized according to their entry frequency into high (≥ 20), moderate/high (10-19), moderate (5-9), and low usage groups (< 5). The data categorized 11% of users in low usage (2 entries), 28% moderate (5 entries), 22% moderate to high (4 entries), and 39% in high usage groups (7 entries). The variation in results is likely a reflection of the caregivers’ differing needs. Factors contributing to this variation may include responsibilities, burden, knowledge, and digital usability. The presence of high usage groups suggests the app was able to meet important caregiver needs, while low usage groups suggest the app allowed for personalized engagement.

**Table 2.** Feature Usage Statistics Across Participants (N = 18)

| **Feature** | **Adoption, n (%)** | **Mean time per use (min)** | **Mean frequency per adopter** |
|---|---|---|---|
| Assessments (13 screening questions) | 16 (88.9) | 1.00 | 2.00 completions |
| Pain Diary | 18 (100.0) | 23.70 per entry | 15.83 entries |
| Tailored Strategies | 12 (66.7) | 7.37 per strategy viewed | 4.58 strategies viewed |
| Library | 7 (38.9) | 0.71 per access | 5.71 accesses |

*Note.* Values represent app usage analytics collected over the study period. Adoption reflects the number and percentage of participants who used each feature at least once. Time values represent mean duration per interaction. Frequency reflects the average number of uses per adopter.

## Discussion

### Adoption and Retention

App analytics indicated strong initial adoption, with all participants enrolling and signing into the app. As the study progressed, user retention remained relatively high, with 88.9% remaining active during the first two weeks and 77.8% showing continued use over all 4 weeks. These findings suggest sustained engagement over the four-week observation period; longer follow-up would be needed to determine whether the app becomes integrated into caregivers’ daily routines. The decrease in engagement reflects general trends in health tracking app usage, which tend to taper off as the novelty of a new app fades and users transition into use for practical necessity (Kidman et al., 2024). Perceptions of limited usefulness may narrow this use to specific features which a caregiver finds most helpful in their care. Prior research suggests that tools offering content relevant to users’ immediate needs can enhance app compliance, while generic content may contribute to higher rates of abandonment (Jakob et al., 2022; Kidman et al., 2024). The limited availability of personalized app features may contribute to a decreased perception of usefulness and lower retention as the study progressed. Additionally, this may reflect competing needs and time constraints of caregivers who may require immediate assistance or assistance in a targeted area.

### Feature Level Usage

Regarding app feature usage, participants demonstrated substantial variation in usage. The most frequently used features included the pain diary and non-medication-related treatments for pain, whereas the information library was used less frequently. This pattern may reflect greater engagement with interactive and personalized features, suggesting that caregivers prioritize tools that are more directly relevant and action-oriented. The pain diary, the most frequently accessed feature, allows caregivers to track observations which are urgent, personal, and connected to their daily experience. It contains an actionable step that can inform care decisions to better communicate with health care providers and promote caregiver independence by offering support in decision-making. Therefore, this may explain the higher relative use of these tools in caregiving.

In comparison, education-focused features demonstrated lower usage. These include basic dementia presentation and statistics, which may not be directly relevant to the user at the point of use. One possible explanation is that these features may require significant time investment, yet only promote passive engagement compared to interactive tools, requiring caregivers to expend additional effort identifying relevant pieces of information. Educational content may also be abstract or generalized, limiting its relevance to immediate caregiving needs and perceived usefulness.

### Design Implications and Key Limitations

App usage data for this study were obtained through in-app usage analytics that tracked the frequency and duration of feature-level interaction. In comparison, common digital interventions may be evaluated through surveys or interviews, which can be impacted by patient cognitive limitations or recall bias. These methods may assess basic usage and participant interaction but fail to capture individual components of app usage and day-to-day engagement. By examining participant behavior through usage analytics, this study provides objective, detailed data that allows for a more comprehensive understanding of how specific app features are used in real-world contexts, rather than relying on self-reported impressions of overall engagement.

Beyond app feature limitations, the sample size used in the study is relatively small. This may limit the representativeness of observed user habits and needs, as well as the generalizability of the findings. The participants were followed for approximately four weeks, which does not accurately reflect long-term usage. Further studies can address these limitations by expanding the sample pool and monitoring usage longitudinally.

### PACE-App Features

The PACE-App provides a resource for organized, evidence-based clinical insights. Although other web applications have been created and tested for dementia pain, they predominantly focus on pain assessment rather than pain management strategies. However, these technologies require clinician familiarity and institutional support, potentially limiting their adaptability for daily use (Hassan et al., 2024). In comparison, the PACE-App offers concise, contextual guidance in managing dementia-related symptoms to mitigate caregiver burden and improve the identification and management of dementia-related pain. By condensing relevant information into a single, usable interface, the PACE-App was designed to reduce caregivers’ cognitive burden and time demands while providing actionable strategies to move beyond behavioral assessment and improve care delivery. Future research will evaluate long-term effectiveness and iterative refinement of the application will be further evaluated based on qualitative user feedback as participant recruitment expands.

## Conclusion

The increasing burden for experienced by caregivers of people with dementia-related symptoms demonstrates a need for accessible and organized information. Digital interventions seek to address this by providing easy-to-use pain assessment tools, resource libraries, and credible, evidence-based information on pain management strategies. The PACE-app integrates these features and additional interactive resources into a single, user-friendly web application. A preliminary study on usability found that most caregivers continued using the app over time, finding some aspects, including the pain diary and non-medication strategies, to be the most helpful. Findings from both quantitative and qualitative app usage analyses suggest that the app can be a promising tool for improving caregiver education and managing dementia-related pain.

## Data Availability

All data produced in the present study are available upon reasonable request to the authors

## Disclosures and Acknowledgments

We would like to extend our sincere gratitude to the participants for contributing their time, feedback, and sharing their valuable experiences.

This study received support from the Alzheimer’s Association (AARGD-22-929062; PI: Chi). The sponsor played no role in the study’s design, execution, data analysis, manuscript preparation, or decision to submit for publication.

## Use of AI Statement

Portions of the manuscript have been edited using artificial intelligence (AI) tools. All AI-generated texts has been thoroughly reviewed and revised by authors to ensure precision and accuracy. The authors are primarily responsible for the study design, data collection, and analysis of content of the manuscript.

